# Body mass index as a predictor of HIV acquisition: post-hoc analysis of data from three HIV prevention trials

**DOI:** 10.64898/2026.12.08.26369973

**Authors:** Geyue Li, Yashna Singh, Lily Zhang, Mary Allen, Julia Hutter, Edith Swann, Lydia Soto-Torres, Nina Marie G. Garcia, Philip Andrew, Shelly Karuna, Glenda Gray, Linda-Gail Bekker, Fatima Laher, Srilatha Edupuganti, Nyaradzo Mgodi, Myron S. Cohen, Lawrence Corey, Zoe Moodie, Holly Janes, Allan de Camp, Michal Juraska, Peter B. Gilbert, Sheetal Kassim, Alison C. Roxby, Yunda Huang

**Affiliations:** Department of Statistics, University of Washington, Seattle, WA, USA; Desmond Tutu HIV Centre, Department of Institute of Infectious Disease and Molecular Medicine, Faculty of Health Sciences, University of Cape Town, Cape Town, South Africa; Vaccine and Infectious Disease Division, Fred Hutchinson Cancer Center, Seattle, WA, USA; Division of Allergy and Infectious Diseases, National Institutes of Health, Bethesda, MD, USA; FHI 360, Durham, NC, USA; Perinatal HIV Research Unit (PHRU), Wits Health Consortium, Faculty of Health Sciences, University of the Witwatersrand, Soweto, Johannesburg, South Africa; Infectious Disease and Oncology Research Institute, Faculty of Health Sciences, University of Witwatersrand, Soweto, Johannesburg, South Africa; South African Medical Research Council, Cape Town, South Africa; Department of Medicine, Division of Infectious Diseases, Emory University School of Medicine, Atlanta, GA, USA; University of Zimbabwe Clinical Trials Research Centre, Harare, Zimbabwe; Department of Medicine, University of North Carolina at Chapel Hill, Chapel Hill, NC, USA; Department of Medicine, University of Washington, Seattle, WA, USA

**Author notes:** Corresponding Author: Yunda Huang, PhD, Associate Professor, Biostatistics, Bioinformatics and Epidemiology Program, Vaccine and Infectious Disease Division, Fred Hutchinson Cancer Center, Mail: 1100 Fairview Ave N M2-C200, Seattle WA 98109. Co-first authors contributed equally (Geyue Li, Yashna Singh).

**Keywords:** HVTN 702, HVTN 703/HPTN 081 and HVTN 704/HPTN 085, Antibody-mediated prevention (AMP) trials, HIV prevention, risk score, HIV vaccine

## Abstract

**Background:** Understanding biological risk factors for HIV acquisition is important in prevention research and implementation, contributing to greater efficiency in the design, recruitment and conduct of HIV-1 prevention studies. Body mass index (BMI) is an understudied possible predictor for HIV.

**Methods:** We included data from 3 placebo-controlled HIV prevention trials of vaccines and monoclonal antibodies. We assessed whether BMI was predictive of HIV acquisition in placebo participants only and in all trial participants. All analyses adjusted for a standardized HIV risk score which included baseline demographic, clinical, and behavioral factors that were deemed predictive of HIV in each trial. Treatment was additionally adjusted for in treatment-pooled analyses, and trial in trial-pooled analyses via Cox proportional hazards models.

**Results:** A total of 8,384 participants with 413 incident HIV diagnoses were included. In treatment-pooled analyses, participants with higher BMI (≥ vs. <25) had a 27% lower likelihood of HIV acquisition (adjusted hazard ratio aHR=0.73 [95% CI: 0.60, 0.89], p=0.002). In placebo-only analyses, participants with higher BMI had a 36% lower likelihood of HIV acquisition (aHR=0.64 [0.47, 0.85], p=0.003). Similar trends were also observed in each trial. Additionally, there was a consistent trend of higher BMI categories associated with lower hazard of HIV when examining effects of underweight, overweight, or obese versus normal BMI.

**Conclusion:** Higher BMI was associated with lower HIV likelihood among both male and female participants across 3 global HIV prevention trials. BMI is an easy-to-measure anthropometric that may reflect the collective influence of other predictors of HIV acquisition.

## Introduction

HIV remains a significant global health challenge. In 2024, an estimated 1.3 million people acquired HIV, underscoring the continued priority of advancing HIV prevention ^1^. Identifying predictors of HIV acquisition may help improve risk screening and prioritize populations in clinical trials so that prevention resources are dedicated toward people most likely to benefit from such programs ^2,3^.

Sexually transmitted infections (STIs) and certain sexual behaviors are well-established predictors of HIV acquisition (e.g., ^2-4^). However, reliance on laboratory-based STI diagnostics can be impractical in many low-resource settings due to high cost and limited availability. Likewise, self-reported sexual behavior data are often affected by recall and social desirability biases. Consequently, there is growing interest in pragmatic, non-behavioral and non-STI predictors that could complement existing predictive tools. Age is one factor frequently included in established risk algorithms (^2,3^), but its predictive performance varies across populations. Beyond age, few easily obtainable variables have been systematically assessed as consistent predictors of HIV acquisition.

Body mass index (BMI) is an objective and routinely collected measure linked to biological and social determinants that may influence HIV susceptibility. However, few studies have rigorously examined its incremental predictive value beyond established factors ^2^.

To address this gap, we conducted an analysis using harmonized individual-level data from three placebo-controlled HIV prevention trials. We assessed whether BMI provides additional information beyond established predictors. We compared two statistical modeling strategies quantifying BMI effects in risk difference (additive) or in hazard ratio (multiplicative) between BMI categories. This work generates hypotheses regarding the potential value of BMI as a scalable, pragmatic marker to support efficient prevention research and implementation.

## Methods

### Study cohorts

We included data from the originally-defined modified intent to treat (MITT) analysis cohort of three most recent placebo-controlled vaccine or monoclonal antibody trials conducted between 2016 to 2021 with publicly available data: HVTN 702 (ALVAC-HIV + gp120-MF59 vaccine) in South African women ^5^, HVTN 703/HPTN 081 (VRC01 monoclonal antibody) in southern African women, and HVTN 704/HPTN 085 (VRC01) in men and transgender people in the Americas/Switzerland ^6^. All participants were living without HIV at enrollment and provided written informed consent in the original trials.

### Statistical Methods

#### BMI categorization

According to the WHO defined thresholds, in the primary analyses, we dichotomized BMI at ≥25 kg/m^2^. In secondary analyses, we used the 4-category classification (underweight <18.5, normal 18.5–<25, overweight 25–<30, obese ≥30) to assess potential non-linear patterns across BMI strata^7^.

#### Risk score

All analyses were adjusted for trial-specific HIV risk scores, constructed using factors that were deemed predictive of HIV (supplementary materials). The risk score was the logit of the predicted outcome probability estimated using the machine learning ensemble algorithm *SuperLearner* ^8^.

#### Multiplicative or additive effect of BMI

We assessed the effect of BMI in each trial, across trials, in placebo participants only, and in all participants across treatment groups. Treatment-pooled analyses adjusted for treatment (vaccine or VRC01 versus placebo) and risk score. We assessed BMI effects on two scales: multiplicative effect quantified as adjusted hazard ratios (aHRs) between BMI categories using Cox proportional hazards models, and additive effect quantified as adjusted risk differences (aRDs) between BMI categories using semi-parametric Cox-Aalen Transformation models ^9^ (supplementary materials). All analyses were implemented in R (version 4.4.1).

## Results

We included data from 8,384 participants with 413 incident HIV diagnoses in the treatment-pooled analysis, and 3,421 participants with 184 diagnoses in the placebo-only analysis (**Figures 1, 2**). The median follow-up time was ∼81 weeks and the crude annual HIV incidence was lower in participants with BMI ≥25 kg/m^2^ than those with BMI <25 kg/m^2^ (treatment-pooled: 2.90% vs 3.98%; placebo-only: 2.95% vs 4.67%). Participants were evenly distributed between treatment groups across the three trials (**Figure S1**). BMI had no or very low correlation with the derived trial-specific risk score (**Figure S2**) or each individual factor (**Figure S3**), supporting the assessment of BMI as an independent predictor of HIV, adjusted for risk score (**Table S1**).

**Figure 1:**
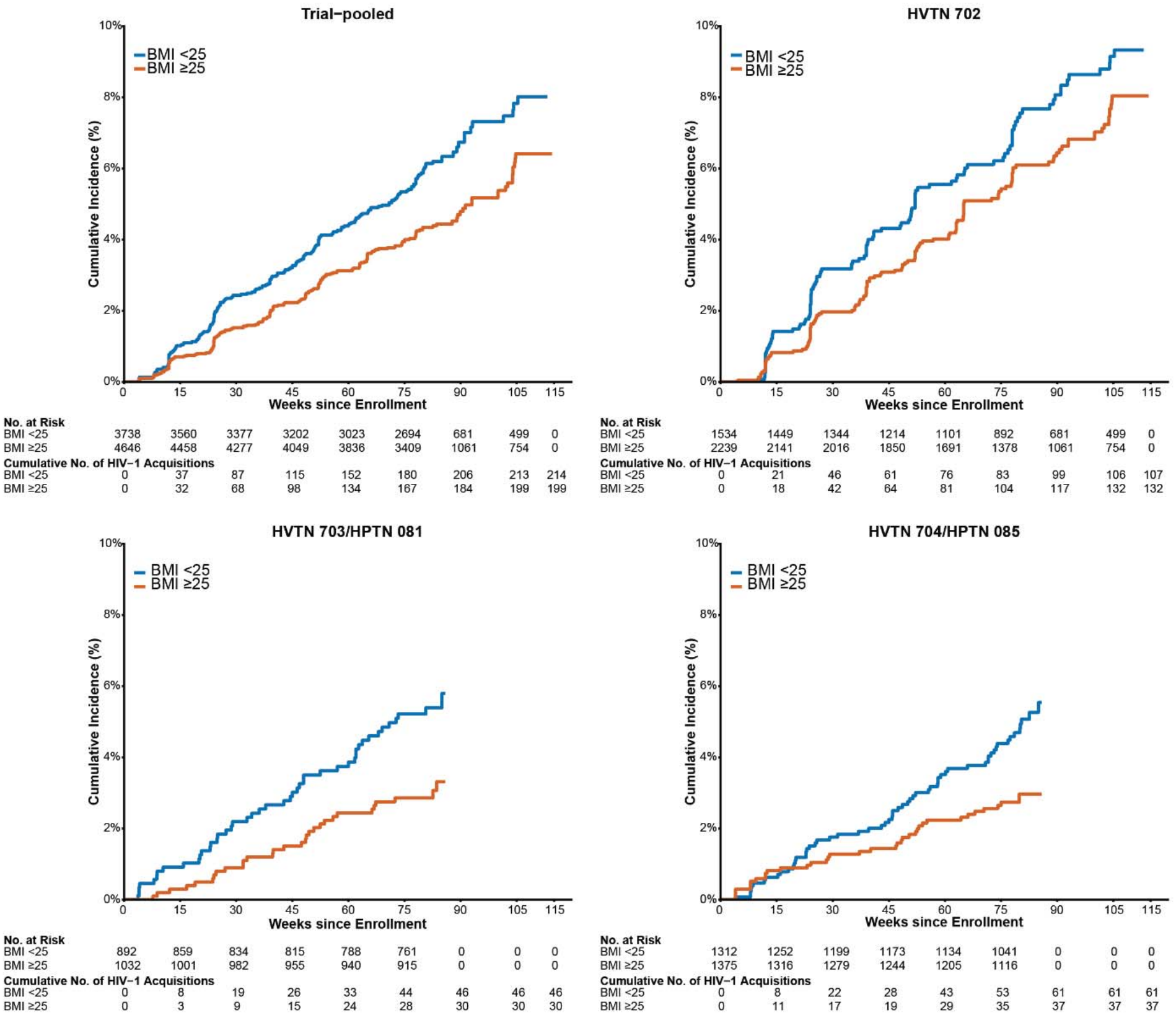
Cumulative incidence curves of HIV infection by body mass index (≥25 vs. < 25 kg/m^**2**^) in each trial and across trials among all trial participants (treatment pooled). No covariate adjustments were applied in the estimation of the curves.

**Figure 2:**
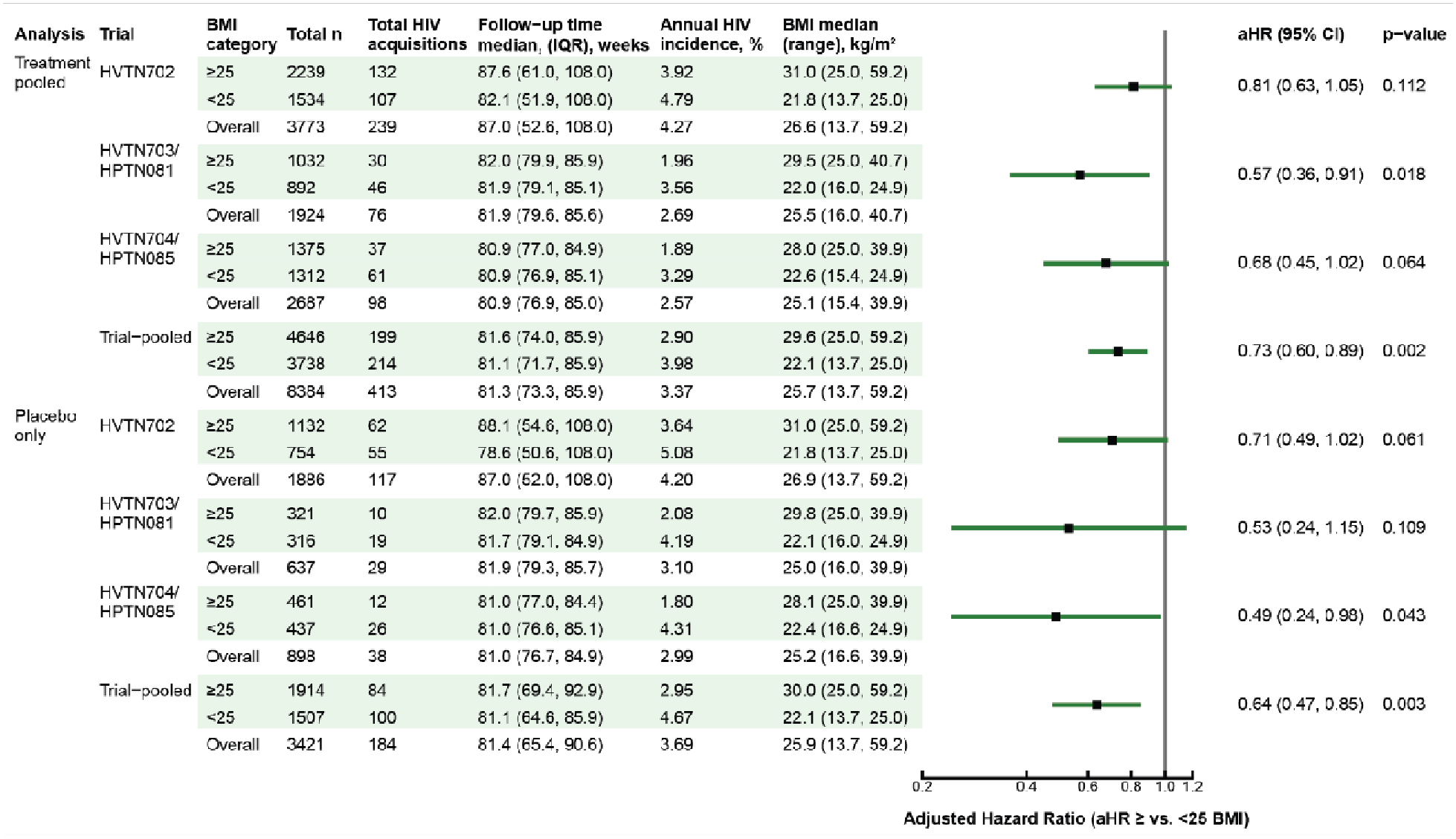
Forest plot of adjusted hazard ratios (BMI ≥ vs. < 25 kg/m^2^) in each trial and across trials (trial-pooled) among all participants (treatment-pooled) and among placebo participants only (placebo only). All analyses adjusted for risk score, treatment (if treatment pooled), and trial (if trial-pooled). aHR: adjusted hazard ratio. 95% CI: 95% confidence interval

In trial-pooled and treatment-pooled analyses, BMI ≥25 kg/m^2^ was associated with a 27% lower likelihood (i.e., hazard) of HIV acquisition (aHR=0.73, 95% CI: [0.60, 0.89]; p=0.002) on the multiplicative hazard ratio scale (**Figure 2**). Trial-specific estimates were directionally consistent, with the strongest evidence in HVTN 703/HPTN 081 (0.57, [0.36, 0.91]; p=0.018), and similar but less statistically significant estimates in HVTN 702 (0.81, [0.63,1.05]; p=0.112) and HVTN 704/HPTN 085 (0.68, [0.45,1.02]; p=0.064). In the placebo-only analysis, results were similar and robust, with a trial-pooled aHR of 0.64 ([0.47, 0.85]; p=0.003).

Consistent results were observed on the additive risk difference scale. BMI ≥25 kg/m^2^ was associated with a 0.02 lower absolute likelihood (i.e., risk) of HIV acquisition (aRD=−0.02, 95% CI: [−0.03, −0.01]; p<0.001) (**Figure S4**). Trial-specific aRDs were also directionally consistent in HVTN 702 (−0.01, [−0.03, 0.01]); HVTN 703/HPTN 081 (−0.03, [−0.05, −0.00]) and HVTN 704/HPTN 085 (−0.02, [−0.04, −0.00]). In the placebo-only analysis, the association remained, with a trial-pooled aRD of −0.03 ([−0.04, −0.01); p=0.001).

Gradient effects were seen when examining effects of underweight, overweight, or obese versus normal BMI. There was a consistent trend of higher BMI categories associated with lower hazard of HIV (**Figure S5**). In the trial-pooled and treatment-pooled analysis, underweight was associated with 68% higher hazard (aHR=1.68, 95% CI: [1.06, 2.66]) and obesity was associated with 28% lower hazard (aHR=0.72, [0.56, 0.92]), while overweight presented a modest (non-significant) reduction (aHR=0.80, [0.63, 1.02]) compared with normal BMI. Similar trends were seen in trial-specific analyses, especially pronounced in HVTN 703/HPTN 081 (African women), but the underweight group showed greater variability due to small numbers of HIV diagnoses (**Figure S6**). Given fewer cases in each category, placebo-only analysis was not performed for 4-category BMI.

## Discussion

In this post-hoc analysis of over 8,000 participants from three HIV prevention trials, we found that higher BMI categories were consistently associated with lower likelihood of HIV acquisition across geographical regions, with the lowest likelihood in the obese group (BMI ≥30) and highest in the underweight group (BMI < 18.5). Our results were also consistent across sex, although the influence of BMI on HIV was smaller with less statistical precision in the trial enrolling men and transgender women than the two trials enrolling women. As BMI has different health implications among men compared to women due to their differences in body composition, future investigations will be needed to confirm this pattern in other male populations.

Multiple potentially bidirectional mechanisms could account for our findings. On one hand, lower BMI could influence other factors that are predictive of HIV acquisition, including number of partners, frequency of sex, and sexual behaviors across age and context ^10-13^. We attempted to adjust for these factors using risk scores that included multiple self-reported measures of sexual behavior. On the other hand, lower BMI, especially underweight (BMI<18.5), could result from conditions associated with HIV acquisition, such as STIs ^14^ and economic deprivation, which may be linked to engagement in behaviors such as transactional sex. The relationship between BMI and infection risk appears to be complex and non-linear. Contrary to our results, existing evidence suggests a U-shaped association, whereby both underweight and obese individuals exhibit increased susceptibility to infections, likely mediated by distinct immunological impairments at each extreme. A hypothesized explanation for this is that underweight status is associated with malnutrition-related immune deficiency, while obesity is characterized by chronic low-grade inflammation and dysregulated immune responses ^15^. We did not observe this pattern. The comparatively lower infection risk observed among individuals with higher BMI in our study may be influenced by non-immunological factors such as differences in exposure patterns, although we did adjust for sexual behaviors linked to potential HIV exposure.

Because of its observational nature, this analysis is intended to identify associations rather than causal relationships and has several limitations. *Firstly*, we did not account for pre-exposure prophylaxis (PrEP) use in the risk score for the two trials conducted in women. Although oral PrEP was offered to participants during both trials, drug levels were detected in only 0.1 – 0.4% of specimens tested ^5,6^. Therefore, it is unlikely that this omission would change the results of our analysis. *Secondly*, the risk score was developed as one single variable integrating the effects of all available demographic, clinical, and behavioral variables. Therefore, interpretation is limited to the influence of each variable and their interactions with BMI on HIV acquisition. *Lastly*, the risk score was developed using the same algorithm but independently within each trial. This was necessary because different individual risk behavior variables were collected in each trial to accommodate study populations with different transmission routes.

In summary, our analysis provides clear evidence for an association between higher BMI and lower likelihood of HIV acquisition among both male and female participants in three HIV prevention trials. Although the underlying mechanisms may be multifaceted and will have to be explored further, our findings highlight the need for additional investigations to examine the role of BMI in the context of other physiological and immunological markers. Despite no single causative mechanism linking BMI to an individual’s likelihood of HIV acquisition, BMI is an easy-to-measure anthropometric that may reflect the collective influence of other predictors of HIV acquisition. Therefore, BMI has potential utility in future prevention efforts, including serving as a simple, objective measure in trial participant enrichment and targeted prevention strategies across populations.

## Acknowledgements

We gratefully acknowledge study participants in the original trials HVTN 702, HVTN 703/HPTN 081, and HVTN 704/HPTN 085 and the protocol development and study implementation teams. We also especially thank Nicole Grunenberg and Mookho Malahleha for their contributions to the original trials.

## Author Contributions

Conceptualization: YH

Data curation: LZ, GG, LGB, FL, MM, SE, NM, MSC

Formal analysis: GL, LZ, YH

Funding acquisition: MSC, LC, PG, YH

Investigation: GL, YS, LZ, JH, ACR, YH

Methodology: ACR, YH

Project administration: NMGG

Resources: ACR, YH

Software: GL, LZ, YH

Supervision: ACR, YH

Validation: LZ, YH

Visualization: GL, LZ

Writing – original draft: GL, YS, LZ, ACR, YH

Writing – review & editing: all authors

## Disclaimer

The content is solely the responsibility of the authors and does not necessarily represent the official views of the National Institutes of Health. GSK was provided the opportunity to perform a courtesy review of the publication.

## Data Availability Statement

The data underlying this article are available at the public data repository Havard Dataverse – HVTN 702: https://dataverse.harvard.edu/dataset.xhtml?persistentId=doi:10.7910/DVN/POTV1R

HVTN 703/HPTN 081 and HVTN 704/HPTN 085:

https://dataverse.harvard.edu/dataset.xhtml?persistentId=doi:10.7910/DVN/GDESJI

The R code used to carry out the analysis presented in this article will be publicly available upon acceptance at https://github.com/YundaHuangLab/BMI-on-HIV-risk-

## References

1. UNAIDS. Global HIV & AIDS statistics — Fact sheet. 2025. Accessed February 24, 2026.

2. Jia KM, Eilerts H, Edun O, et al. Risk scores for predicting HIV incidence among adult heterosexual populations in sub-Saharan Africa: a systematic review and meta-analysis. J Int AIDS Soc. Jan 2022;25(1):e25861. doi:10.1002/jia2.25861

3. Smith DK, Pals SL, Herbst JH, Shinde S, Carey JW. Development of a clinical screening index predictive of incident HIV infection among men who have sex with men in the United States. J Acquir Immune Defic Syndr. Aug 1 2012;60(4):421–7. doi:10.1097/QAI.0b013e318256b2f6

4. Looker KJ, Elmes JAR, Gottlieb SL, et al. Effect of HSV-2 infection on subsequent HIV acquisition: an updated systematic review and meta-analysis. Lancet Infect Dis. Dec 2017;17(12):1303–1316. doi:10.1016/S1473-3099(17)30405-X

5. Gray Glenda E, Bekker L-G, Laher F, et al. Vaccine Efficacy of ALVAC-HIV and Bivalent Subtype C gp120–MF59 in Adults. New England Journal of Medicine. 2021/03/24 2021;384(12):1089–1100. doi:10.1056/NEJMoa2031499

6. Corey L, Gilbert PB, Juraska M, et al. Two Randomized Trials of Neutralizing Antibodies to Prevent HIV-1 Acquisition. N Engl J Med. Mar 18 2021;384(11):1003–1014. doi:10.1056/NEJMoa2031738

7. Obesity: preventing and managing the global epidemic. Report of a WHO consultation. World Health Organ Tech Rep Ser. 2000;894:i-xii, 1–253.

8. Seaton KE, Huang Y, Karuna S, et al. Pharmacokinetic serum concentrations of VRC01 correlate with prevention of HIV-1 acquisition. eBioMedicine. 2023/07/01/ 2023;93:104590. doi:10.1016/j.ebiom.2023.104590

9. Ning X, Pan Y, Sun Y, Gilbert PB. A semiparametric Cox-Aalen transformation model with censored data. Biometrics. Dec 2023;79(4):3111–3125. doi:10.1111/biom.13895

10. Gordon LP, Diaz A, Soghomonian C, et al. Increased Body Mass Index Associated with Increased Risky Sexual Behaviors. J Pediatr Adolesc Gynecol. Feb 2016;29(1):42–7. doi:10.1016/j.jpag.2015.06.003

11. Kershaw TS, Arnold A, Lewis JB, Magriples U, Ickovics JR. The skinny on sexual risk: the effects of BMI on STI incidence and risk. AIDS Behav. Oct 2011;15(7):1527–38. doi:10.1007/s10461-010-9842-5

12. Lowry R, Robin L, Kann L, Galuska DA. Associations of body mass index with sexual risk-taking and injection drug use among US high school students. J Obes. 2014;2014:816071. doi:10.1155/2014/816071

13. Meanley S, Hickok A, Johns MM, Pingel ES, Bauermeister JA. Body mass index, body esteem, and unprotected receptive anal intercourse among young men who have sex with men who seek partners online. Arch Sex Behav. May 2014;43(4):735–44. doi:10.1007/s10508-013-0159-0

14. Wand H, Ramjee G. High prevalence of obesity among women who enrolled in HIV prevention trials in KwaZulu-Natal, South Africa: healthy diet and life style messages should be integrated into HIV prevention programs. BMC Public Health. Feb 21 2013;13:159. doi:10.1186/1471-2458-13-159

15. Dobner J, Kaser S. Body mass index and the risk of infection - from underweight to obesity. Clin Microbiol Infect. Jan 2018;24(1):24–28. doi:10.1016/j.cmi.2017.02.013

