## Supplementary Materials for "Body mass index as a predictor of HIV acquisition: post-hoc analysis of data from three HIV prevention trials"

*Supplemental Materials*

1. **Risk score method**

Within each of the three trials, the placebo group data were used to derive a baseline risk score (as a proxy of an individual’s HIV-1 exposure) for every placebo and vaccine/mAb recipient defined as the logit of predicted HIV acquisition likelihood as previously described ^1,2^. Briefly, ensemble learning implemented via the *SuperLearner* package (version 2.0.26) in R (version 4.2.1) was used to build the risk score using demographic, clinical and behavioral risk variables collected at baseline (pre-treatment) in each trial. The same libraries were used in the *SuperLearner* package ^3,4^, including SL.glm, SL.glm.interaction, SL.ranger, SL.gam, SL.glmnet, SL.xgboost and SL.mean. In the construction of the trial-specific risk score, variables from each trial were included if there were less than 5% missing data in placebo recipients; missing data for both placebo and vaccine/mAb recipients were then imputed using the *mice* R package (version 3.17.0). The list of variables that were included in the construction of the risk score are shown below for each trial.

**HVTN702 ^5^ baseline variables included in the construction of the risk score:**

1. Age (categorical): <=21, 22-25, >25

2. Age (numeric)

3. Birth control method at baseline: Implant w/o Injectable, Injectable, Oral w/o (Injectable/Implant), Other

4. Living with main sex partner: Yes, No, Not Applicable

5. Main sex partner has other partners: Yes/Don't Know, No, Not Applicable

6. Region: West/East Cape, Central, KwaZulu-Natal

7. Unprotected sex with HIV+ partner: Yes/Don't Know, No, Not Asked

8. Condom use always: Always, Sometimes/Never

9. Sexual orientation: Heterosexual, non-Heterosexual

10. Number of sex partners in past month >= 2 (Female median value): Yes, No

11. Genital sores: Yes, No

12. Number of sex acts in past month >= 7 (Female median value): Yes, No

13. Sex with HIV+ partner: Yes/Don't Know, No

14. Unprotected sex with alcohol use: 1+ times, Never

15. Oldest sex partner older than 26: Yes, No

16. Vaginal insert for sex: Yes, No

17. Anal sex: Yes, No

18. Exchange services for sex: Yes, No

19. Genital discharge: Yes, No

**HVTN703/HPTN081 ^6^ baseline variables included in the construction of the risk score:**

1. Age (categorical): 18-20, 21-30, 31-50
2. Age (numeric)

3. Country: Botswana, Malawi, South Africa, Tanzania/Mozambique/Kenya, Zimbabwe

4. Study Site: Blantyre, Botha's Hill, Cape Town, Chatsworth, Gabarone, Harare-Parirenyatwa, Harare-Seke South, Harare-Spilhaus, Johannesburg, Kisumu-KEMRI, Lilongwe, Mamelodi, Soweto-Bara, Vulindlela, eThekwini, Other

5. Heroin, prescription pain killers use: 1+ times, Never

6. Marijuana, dagga, K2, spice use: Yes, No

7. MDMA or Ecstasy use: 1+ times, Never

8. Syphilis: Yes, No

9. Inject any drugs to get high: Yes, No

10. How often drink alcohol: 2-3 times a week, 2-4 times a month, 4 or more times a week, Monthly or less, Never

11. Smoke cigarettes or e-cigs (Vape): Yes, No

12. Chlamydia: Yes, No

13. Gonorrhea: Yes, No

14. How many alcoholic drinks: 1 or 2, 3 or 4, 5 or 6, 7 to 9, 10 or more, Never

15. How often 6 or more drinks at once: Daily or almost daily, Weekly, Less than monthly, Monthly, Never

**HVTN704/HPTN085 ^6^ baseline variables included in the construction of the risk score:**

1. Age (categorical): 18-20, 21-30, 31-40, 41-50
2. Age (numeric)

3. Country: Brazil, Peru, Switzerland, United States

4. Ethnicity: Hispanic or Latino/a, Not Hispanic or Latino/a

5. PrEP use: Yes, No

6. Race: Asian, Black or African American, Multi-racial, White, Other

7. Study Site: Atlanta - Emory University, Atlanta - Ponce de Leon, Birmingham - Univ of Alabama, Boston - Brigham and Women's, Boston - Fenway Health, Chapel Hill, Cleveland, Columbia - Bronx Prevention, Columbia - Harlem Prevention, George Washington University, Iquitos, Lausanne, Lima – Peru, Lima - San Marcos, Lima - San Miguel, Lima - Via Libre, Los Angeles – UCLA, NYBC Union Square, Nashville, New Jersey Medical School, New York - Columbia University, Philadelphia/U of Pennsylvania, Rio de Janeiro, Rochester, San Francisco General Hospital, UW: FHCRC

8. How often drink alcohol: 2-3 times a week, 2-4 times a month, 4 or more times a week, Monthly or less, Never

9. Amphetamine or methamphetamine use: 1+ times, Never

10. Heroin, prescription pain killers use: 1+ times, Never

11. Inject any drugs to get high: Yes, No

12. Crack cocaine use: 1+ times, Never

13. MDMA or Ecstasy use: 1+ times, Never

14. Popper use: 1+ times, Never

15. Syphilis: Yes, No

16. Powder cocaine use: 1+ times, Never

17. Smoke cigarettes or e-cigs (Vape): Yes, No

18. How often use marijuana, dagga, K2, spice: Once per week or less, 2-3 times a week, 4-6 times a week, Every day, Never

19. How many alcoholic drinks have: 1 or 2, 3 or 4, 5 or 6, 7 to 9, 10 or more, Never

20. How often 6 or more drinks at once: Weekly – daily, Less than monthly, Monthly, Never

21. How many people have vaginal or anal sex with (numeric)

22. Drugs use: 1+ times, Never

23. Amphetamine or methamphetamine use: 1+ times, Never

24. A family member, or close friend ever had an IV infusion: Yes, No

25. Have vaginal or anal sex within 2 hours of you using Poppers: Yes, No

26. Have vaginal or anal sex within 2 hours of you using crack cocaine: Yes, No

27. Have vaginal or anal sex within 2 hours of you using MDMA or Ecstacy: Yes, No

28. How often use a condom during vaginal or anal sex: 1, 2, 3, 4

29. Have vaginal or anal sex while were drunk: Yes, No

30. Have vaginal or anal sex within 2 hours of you using marijuana: Yes, No

31. Have vaginal or anal sex within 2 hours of you using Poppers: Yes, No

2. **Statistical models**
   2.1 **Cox Proportional Hazard models to estimate multiplicative effect of BMI**

To estimate the multiplicative effect of BMI on HIV acquisition, we fitted Cox proportional hazards models with Efron’s method for ties using the *survival* package in R (version 4.4.1). BMI was modeled either as a binary indicator (BMI ≥25 vs <25) or, in the secondary analysis, as a 4-category categorical variable (underweight <18.5, normal 18.5–<25, overweight 25–<30, obese ≥30 kg/m²). All models adjusted for the trial-specific standardized HIV risk score as a multiplicative term. Treatment assignment was additionally included as a covariate in treatment-pooled analyses. For trial-pooled estimates, we fitted a stratified Cox model allowing trial-specific baseline hazards while estimating common regression coefficients across trials.

2.2 **Cox-Aalen Transformation models to estimate additive effect of BMI**

To estimate the additive effect of BMI, we implemented a semiparametric Cox–Aalen transformation model following Ning et al. ^7^. For trial-specific analyses, we evaluated effects up to the end of follow-up period observed in each trial. For trial-pooled analyses, we used a common follow-up interval equal to the minimum of the trial-specific intervals and administratively censored all participants at this time. This approach ensured that pooled additive-scale estimands (risk differences) were computed over the same time window across trials. The model was fitted on the grid of distinct observed event times, with the baseline hazard represented nonparametrically as step-function increments at event times. We specified BMI in the additive component as a time-varying absolute shift in hazard, together with an intercept term, while the risk score (and treatment, in treatment-pooled analyses) entered the multiplicative component through a log-link, consistent with the Cox–Aalen transformation formulation used by Ning et al. ^7^. Estimation of the parameters was carried out using the Expectation–Solving (ES) algorithm, which iteratively alternates between computing subject-specific weights under censoring (E-step) and solving the resulting estimating equations for the regression coefficients and hazard increments (S-step). Variance estimates were obtained from the ES-based observed information matrix, and Wald-type confidence intervals and two-sided p-values were reported.

We fitted the additive models separately within each trial to obtain trial-specific adjusted risk differences for BMI ≥25 vs <25 using data within the trial-specific follow up period. For trial-pooled analyses, we additionally fitted a model that allowed trial-specific baseline hazard increments while estimating a common BMI additive effect and common multiplicative regression coefficients across trials, within the common follow up period across trials.

**References**

1.	Seaton KE, Huang Y, Karuna S, et al. Pharmacokinetic serum concentrations of VRC01 correlate with prevention of HIV-1 acquisition. *eBioMedicine*. 2023/07/01/ 2023;93:104590. doi:<https://doi.org/10.1016/j.ebiom.2023.104590>

2.	Fong Y, McDermott AB, Benkeser D, et al. Immune correlates analysis of the ENSEMBLE single Ad26.COV2.S dose vaccine efficacy clinical trial. *Nature Microbiology*. 2022/12/01 2022;7(12):1996-2010. doi:10.1038/s41564-022-01262-1

3.	van der Laan MJ, Polley EC, Hubbard AE. Super Learner. 6(1)Statistical Applications in Genetics and Molecular Biology. doi:doi:10.2202/1544-6115.1309

4.	*SuperLearner: Super Learner Prediction*. Version R package version 2.0-30. 2023. <https://CRAN.R-project.org/package=SuperLearner>

5.	HIV Vaccine Trials Network Statistics and Data Management Center. Data from: HVTN 702 Efficacy Manuscript (NEJM). 2025;Version 2. *Harvard Dataverse*. doi:<https://doi.org/10.7910/DVN/POTV1R>

6.	HIV Vaccine Trials Network Statistics and Data Management Center. Data from: HVTN703/HPTN081 + HVTN704/HPTN085 AMP Trials Primary Results. 2025;Version 2. *Harvard Dataverse*. doi:<https://doi.org/10.7910/DVN/GDESJI>

7.	Ning X, Pan Y, Sun Y, Gilbert PB. A semiparametric Cox-Aalen transformation model with censored data. *Biometrics*. Dec 2023;79(4):3111-3125. doi:10.1111/biom.13895

**Table S1: Effects of BMI (≥ vs. < 25 kg/m^2^) and risk score on HIV acquisition by trial.** Multiplicative effect of the risk score was considered in both the Cox and Cox-Aalen models.

| **Trial** | **Model** | **Effect of BMI** | **95% CI** | **Effect of Risk score** | **95% CI** |
| --- | --- | --- | --- | --- | --- |
| HVTN 702 | Cox | aHR = 0.813 | (0.630, 1.049) | aHR = 1.508 | (1.312, 1.733) |
|  | Cox-Aalen | aRD = -0.013 | (-0.035, 0.008) | aHR = 1.507 | (1.300, 1.747) |
| HVTN703/  HPTN081 | Cox | aHR = 0.570 | (0.358, 0.907) | aHR = 1.111 | (0.888, 1.389) |
|  | Cox-Aalen | aRD = -0.028 | (-0.053, -0.002) | aHR = 1.111 | (0.871, 1.417) |
| HVTN704/  HPTN 085 | Cox | aHR = 0.676 | (0.447, 1.023) | aHR = 1.712 | (1.408, 2.081) |
|  | Cox-Aalen | aRD = -0.021 | (-0.040, -0.001) | aHR = 1.713 | (1.451, 2.022) |

**Figure S1: Distribution of BMI by treatment group/arm within each trial.** The horizontal dashed line shows BMI at 25 kg/m^2^. The effect of BMI ≥ vs. < 25 kg/m^2^ was assessed in the primary analysis of this study. The original VRC01 monoclonal antibody trials (HVTN 703/HPTN 081 and HVTN 704/HPTN 085) excluded enrolling participants with BMI > 40 kg/m^2^.
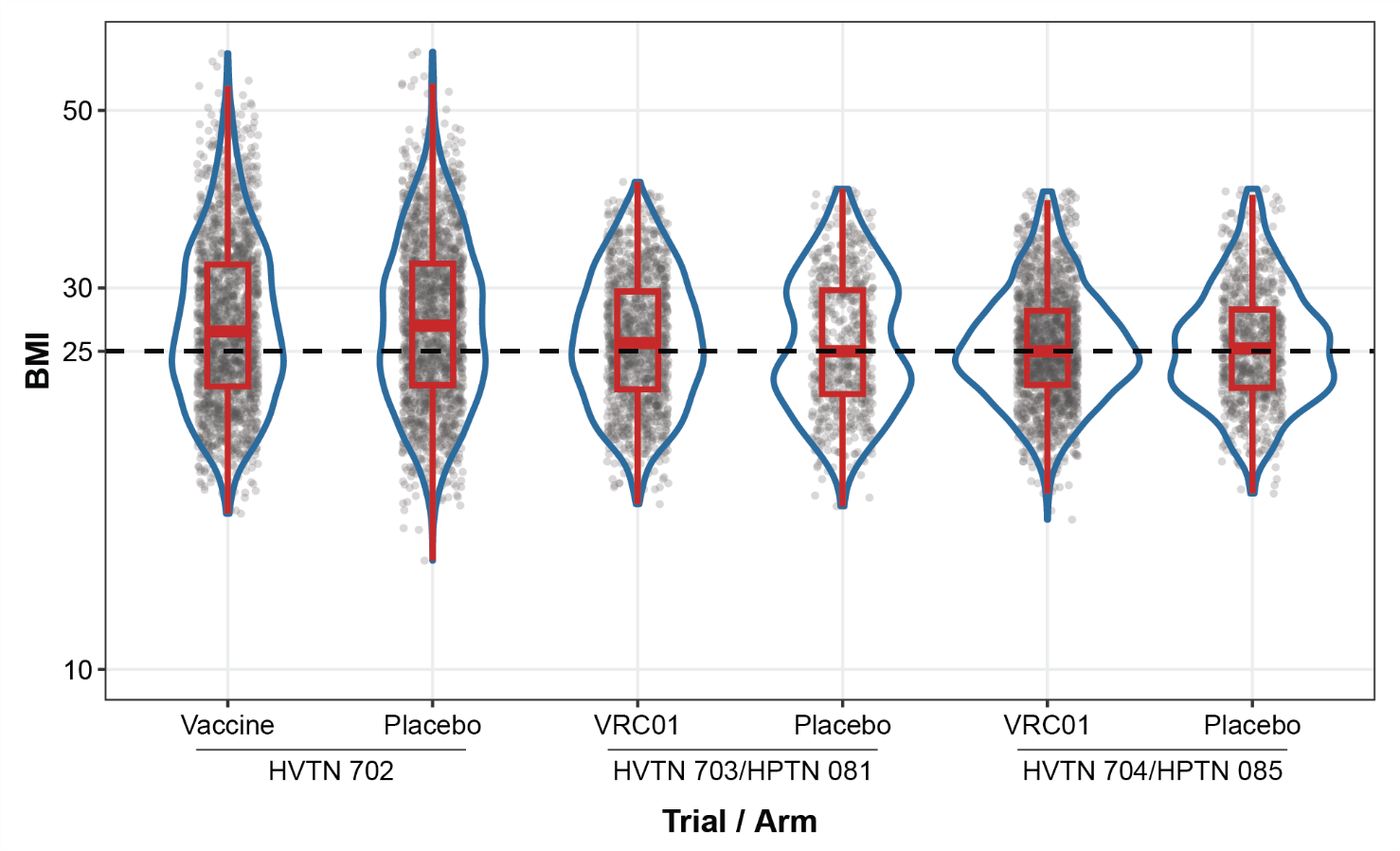

**Figure S2: Correlation between risk score and BMI in each trial and across trials among all participants (treatment pooled).** The solid line and shaded area are the fitted linear regression line and point-wise 95% confidence intervals.

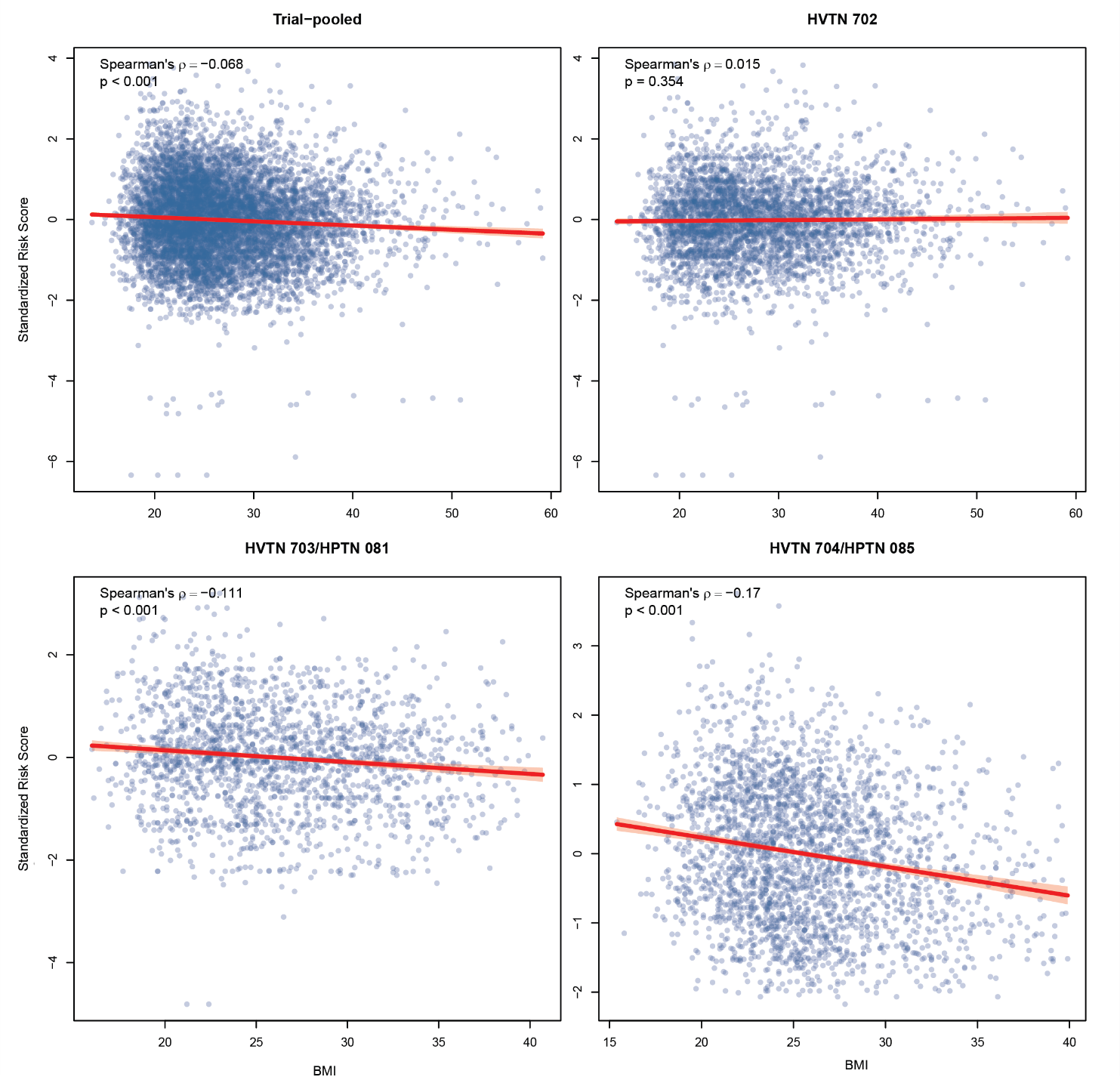

**Figure S3:** **Distribution of each individual factor by 4-category BMI among all participants (treatment-pooled) in each trial.** Only factors included in the construction of each trial-specific risk score as listed in *Section 1. Risk Score Method* were considered.

**HVTN 702**

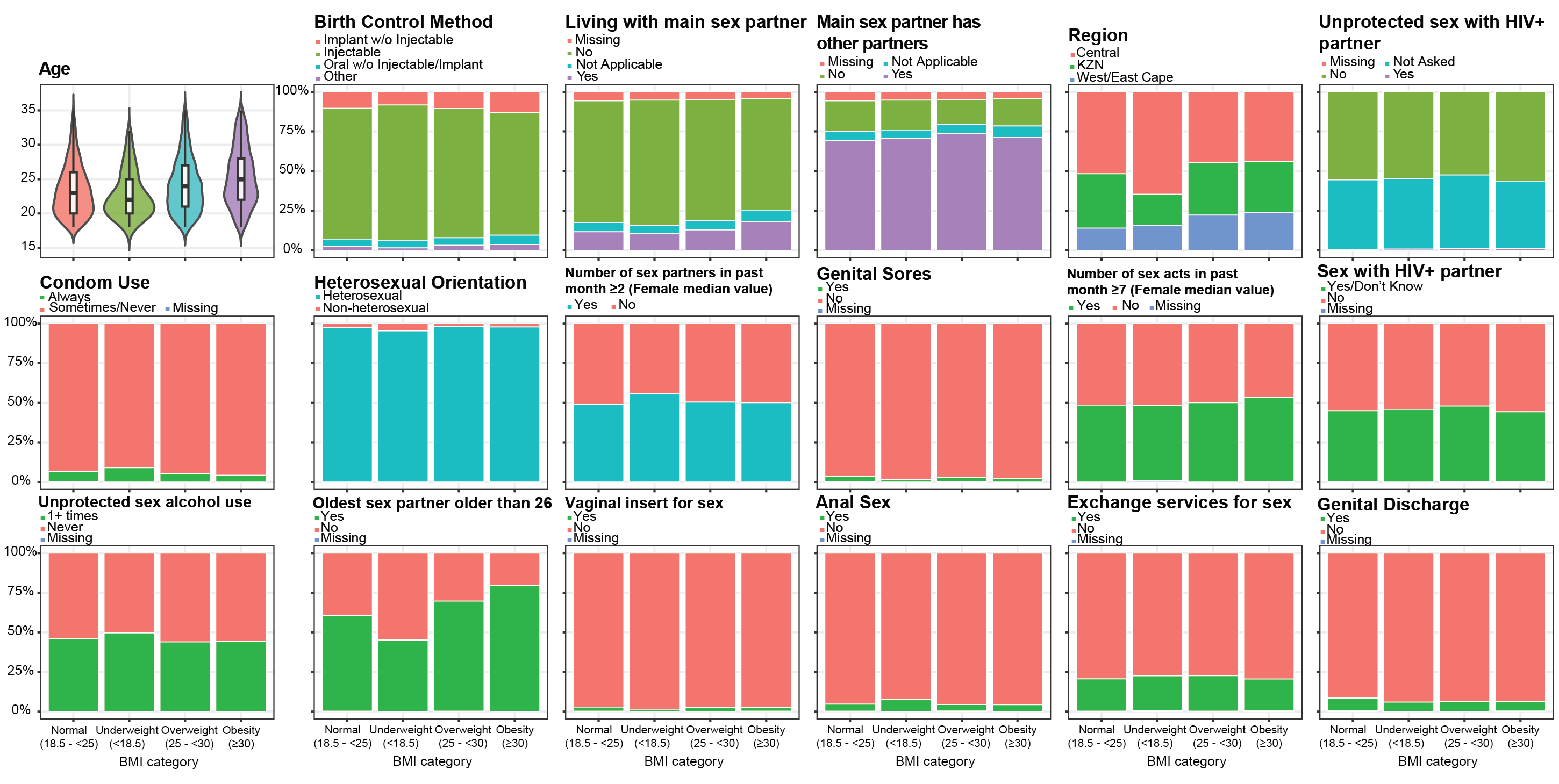

**HVTN 703/HPTN 081**

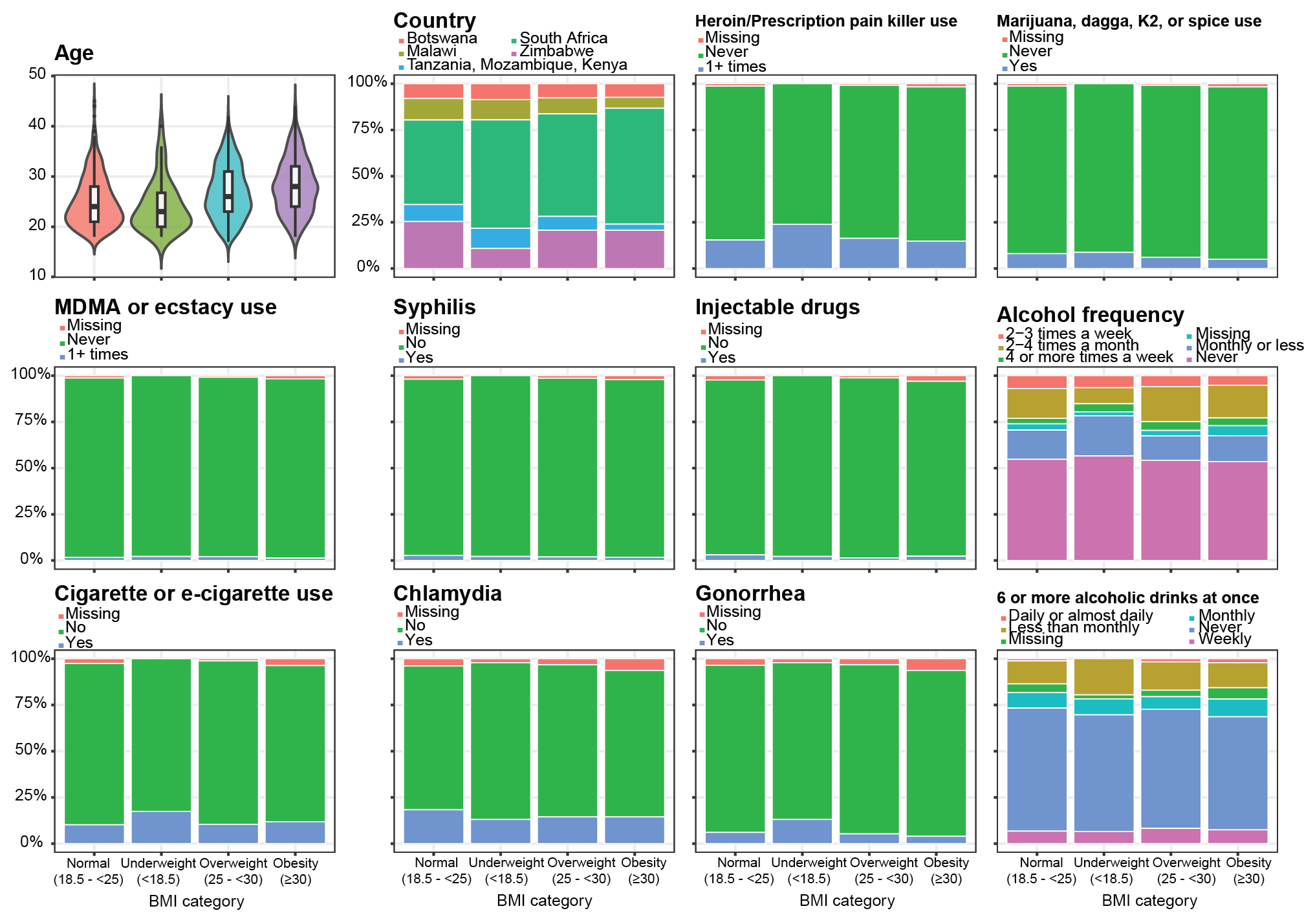

**HVTN 704/HPTN 085**

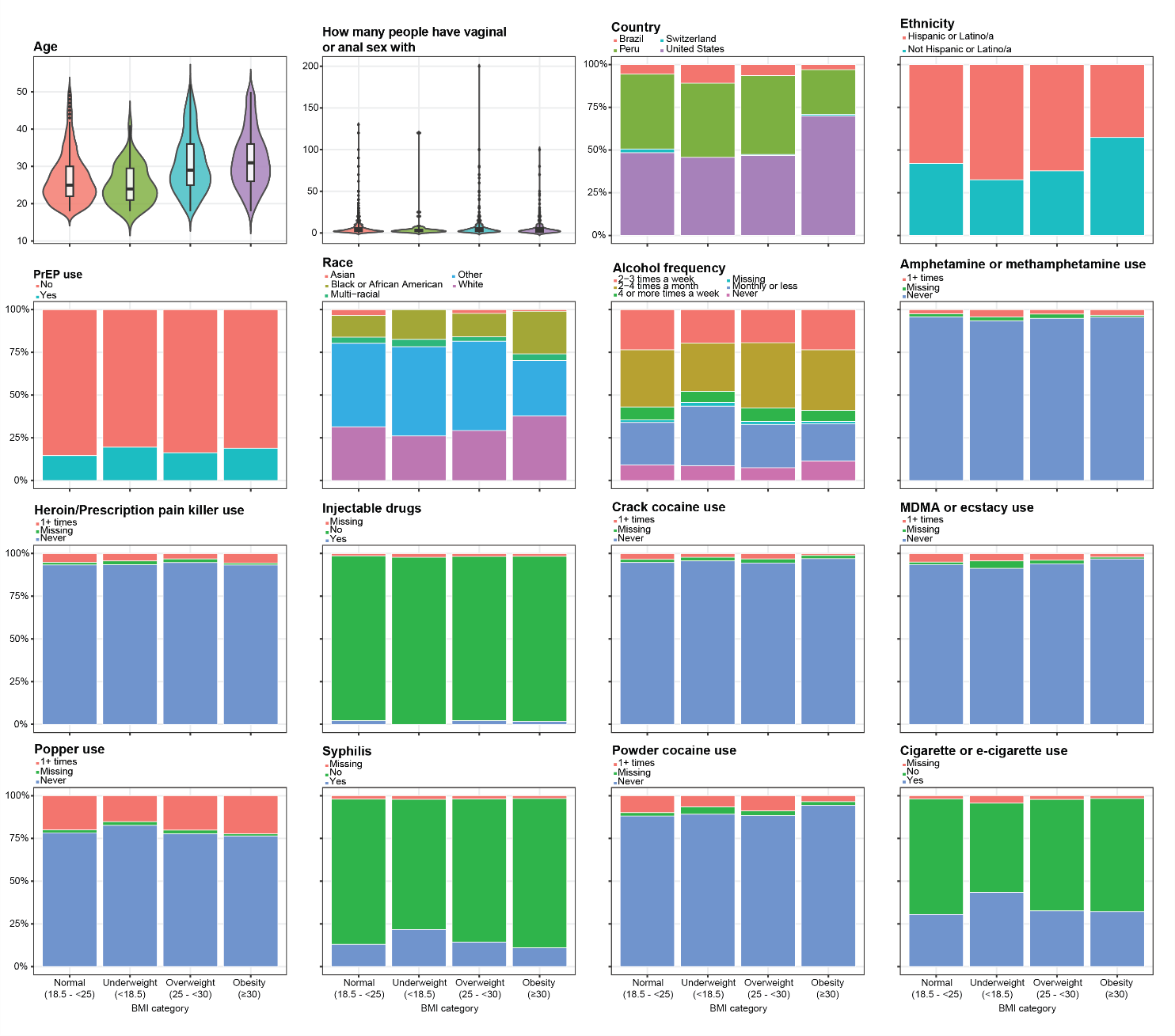

**HVTN 704/HPTN 085 continued**

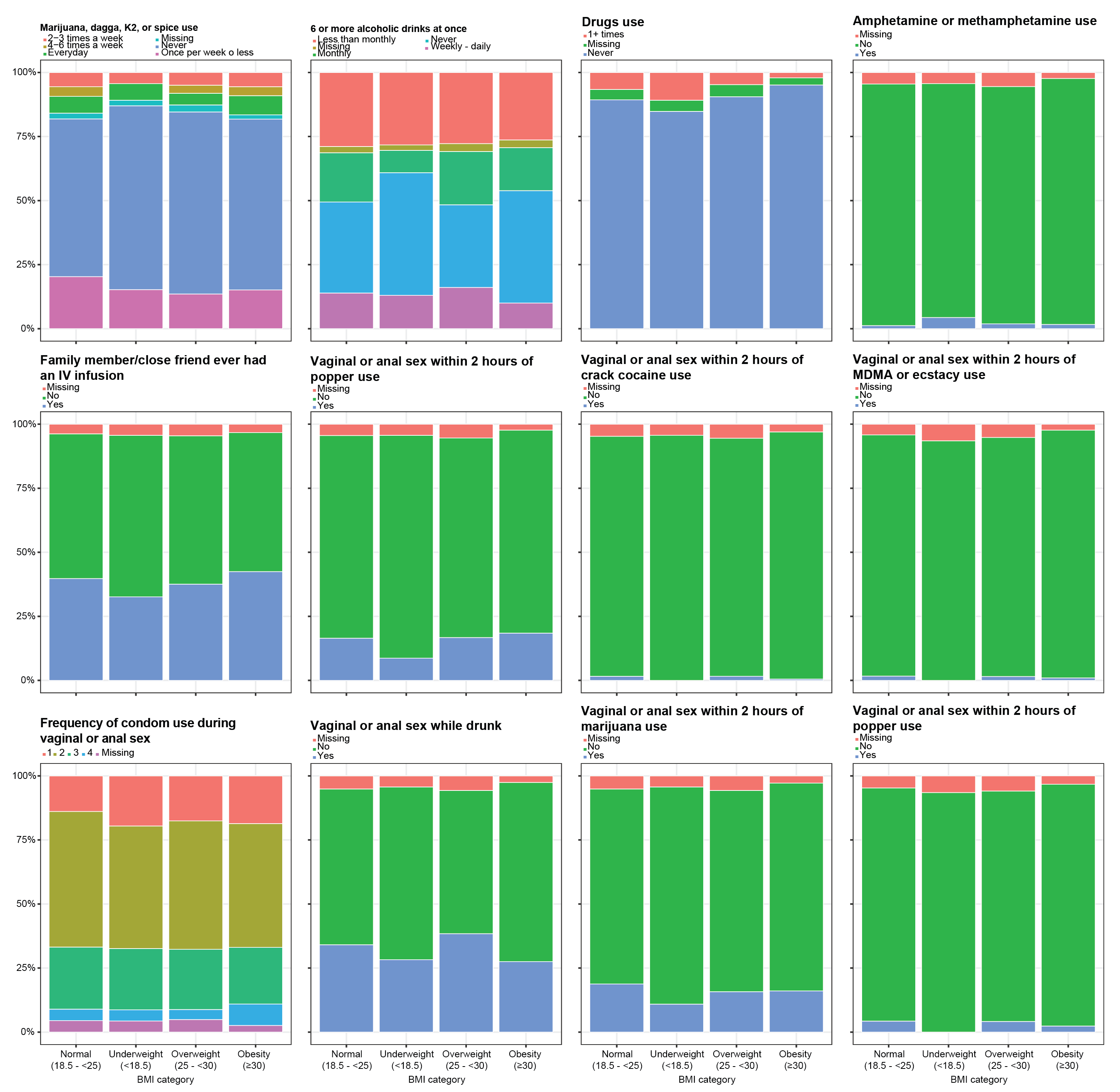

**Figure S4:** **Forest plot of adjusted risk difference (BMI ≥ vs. < 25 kg/m^2^) in each trial and across trials among all participants (treatment-pooled) and among placebo participants only (placebo only).** All analyses adjusted for risk score, treatment (if treatment pooled), and study (if study pooled). aRD: adjusted risk difference. 95% CI: 95% confidence interval.

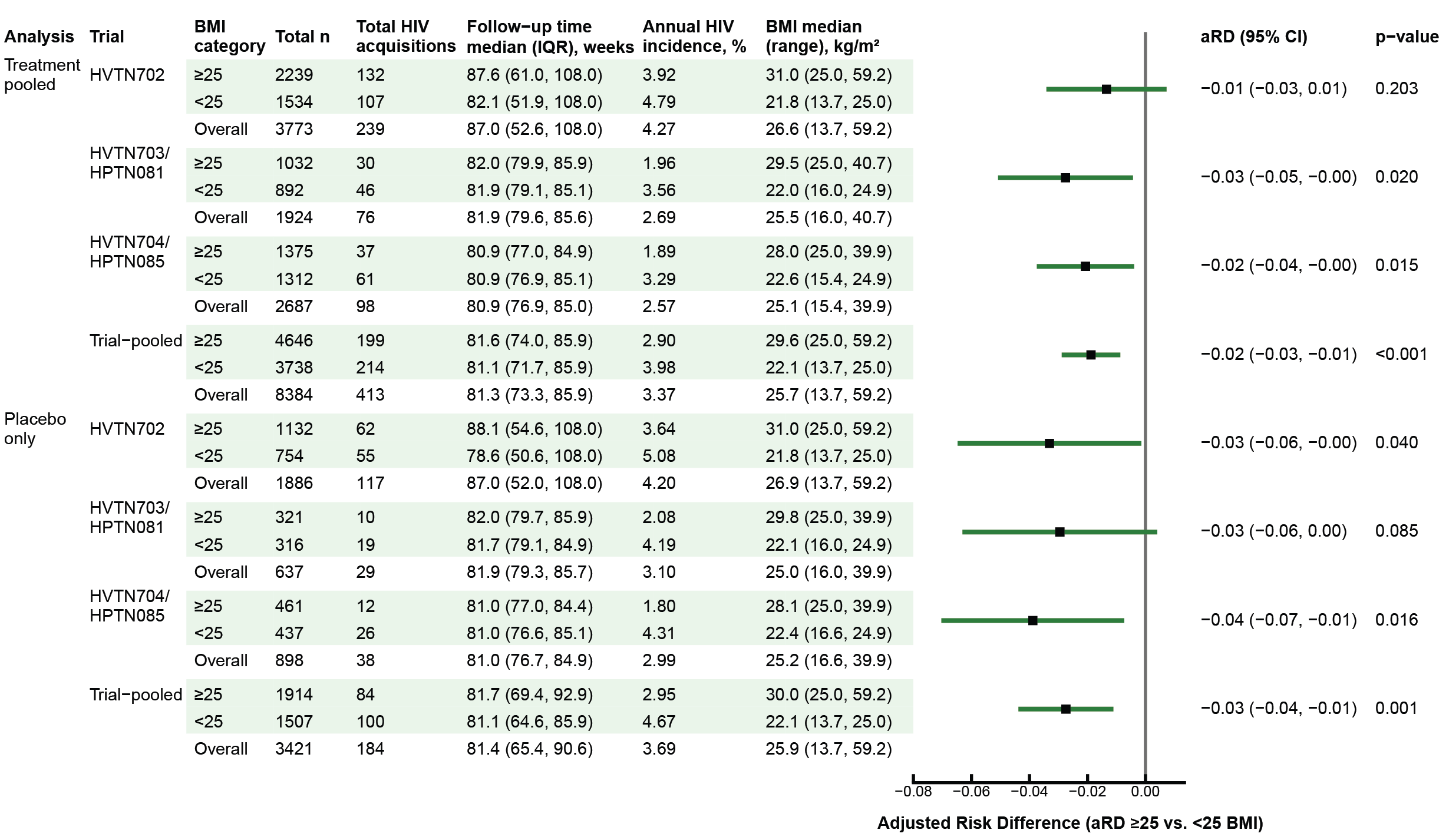

**Figure S5:** **Cumulative incidence curves of HIV infection by BMI category in each trial and across trials among all trial participants.** No covariate adjustments were applied in the estimation of the curves.

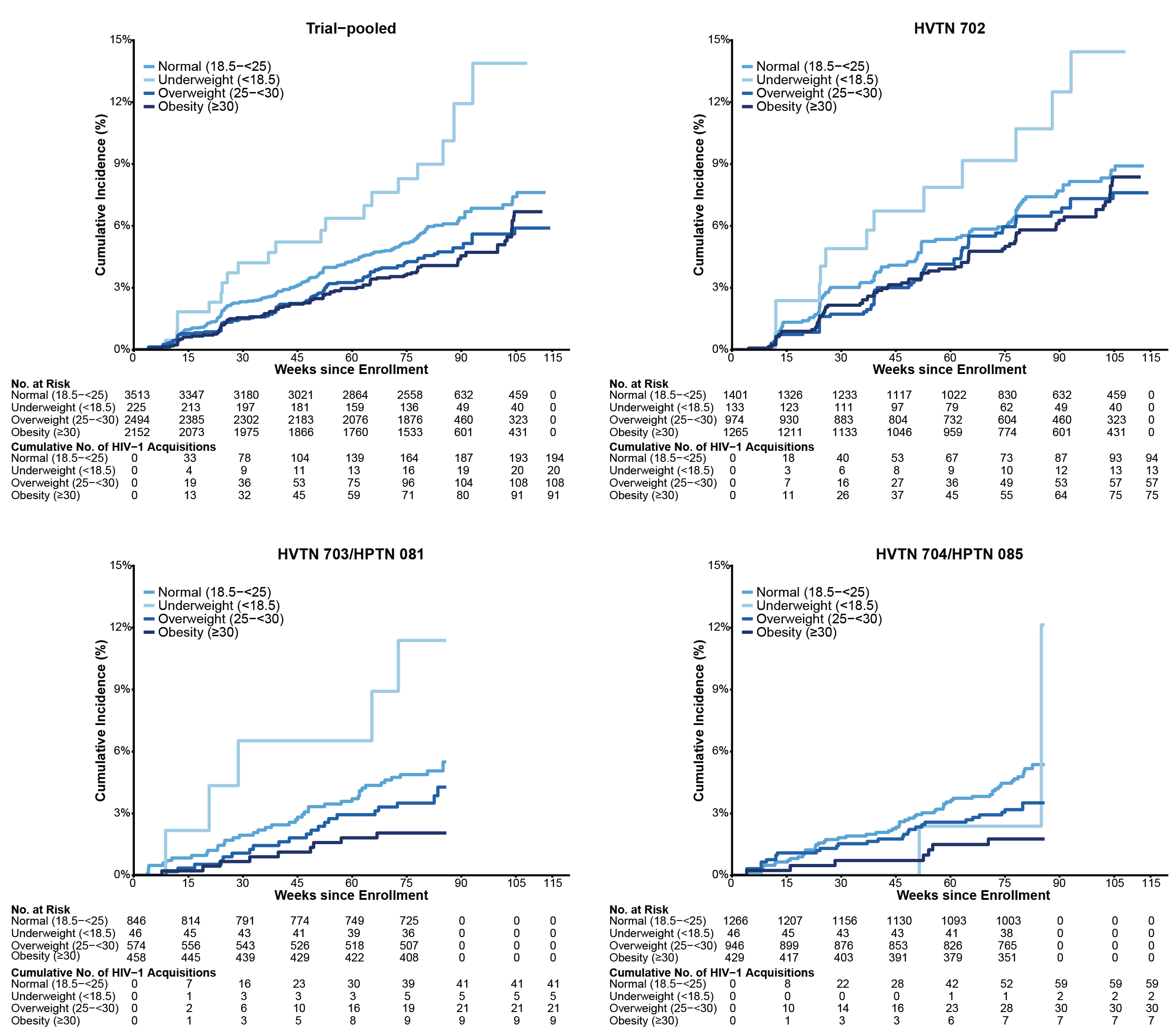

**Figure S6:** **Forest plot of adjusted hazard ratio for 4-category BMI in each trial and across trials among all participants (treatment-pooled).** All analyses adjusted for risk score, treatment, and study (if study pooled).  aHR: adjusted hazard ratio. 95% CI: 95% confidence interval.

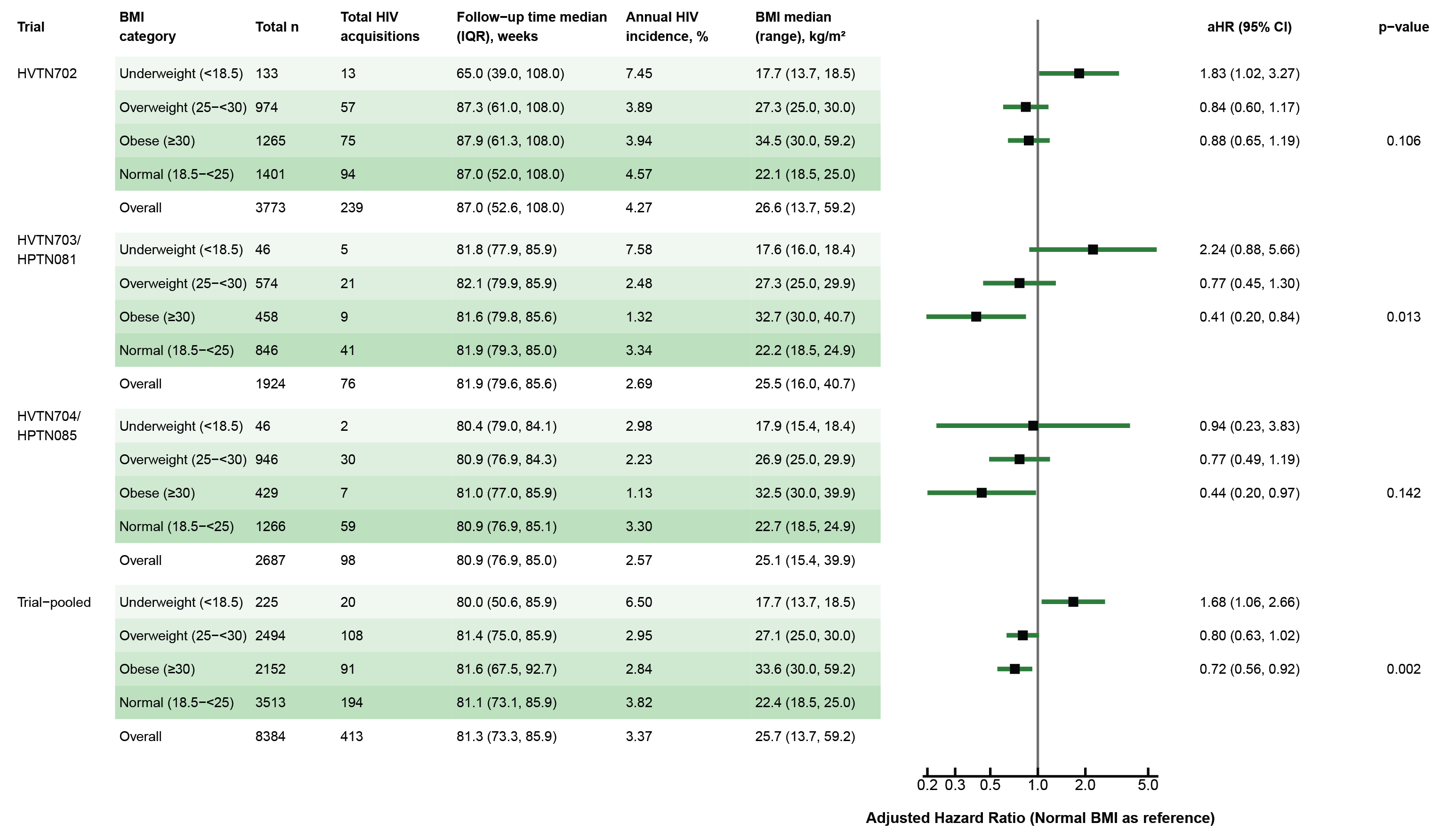
